# Identification of novel genomic risk loci in premenstrual dysphoric disorder via transcriptomic imputation in a multi-ancestral adolescent population

**DOI:** 10.64898/2026.12.21.26371118

**Authors:** Keira J.A. Johnston, Alexandra Scalici, Kelly Deng, Julia Ciarcia, Laura M. Huckins

## Abstract

Premenstrual dysphoric disorder (PMDD) is a poorly understood and debilitating disorder that impacts 3-8% of menstruating individuals, marked by a spectrum of psychiatric symptoms distinguished by their intensity and impairment, primarily emotional dysregulation, depression, and anxiety. While genetic studies have identified potential heritability, genome-wide association studies (GWAS) are currently lacking due to challenges in diagnosing and monitoring PMDD prospectively. Existing treatments, including serotonin reuptake inhibitors (SSRIs), pose risks such as suicidality, necessitating further exploration of novel pharmacological approaches. Although attaining directly measured values for gene expression within human tissues is often unfeasible, especially in PMDD, genetically regulated gene expression (GREX) can be derived by utilizing prediction models trained by multi-omics datasets. Here, we derived a unique PMDD phenotype score (PMDD_score_) in a sample of adolescents, examined its association with psychiatric symptoms and diagnoses, with polygenic risk for suicidality, premenstrual syndrome, and psychotic depression, conducted the first multi-ancestry PMDD_score_ GWAS followed by application of a transcriptomic imputation method (PrediXcan) to find genetically regulated gene expression (GREX) across 52 tissues and cell types associated with PMDD_score_. We identified 9 unique experiment-wide-significant gene-tissue associations and three genomics-informed drug repurposing targets for PMDD.

## Introduction

Premenstrual dysphoric disorder (PMDD) is a poorly understood and debilitating disorder that impacts 3-8% of menstruating individuals between menarche and menopause ^1–3^. While 47.8-90% ^2^ of menstruating individuals experience premenstrual syndrome (PMS), characterized by at least one moderate to severe psychological, physical, and affective symptoms during the luteal phase of menstruation that subside after the start of menstruation ^4^, PMDD is considered a distinct, severe condition. Psychiatric symptoms of PMDD include emotional dysregulation, depression, fatigue, anxiety, suicidality and irritability ^1,5^. Physical symptoms can include severe bloating, joint pain, sleep issues, appetite changes, and fatigue^2,3^.

Although symptoms can overlap with other mood disorders like borderline personality disorder (BPD) and major depressive disorder (MDD), PMDD is a diagnosable disorder in its own right, and primarily characterized by its predictable and cyclical symptom onset with menses^4,6,7^. In addition, in diagnosing PMDD, premenstrual exacerbation of an existing psychiatric disorder must be ruled out (although psychiatric disorders such as major depression and personality disorders may co-occur with PMDD)^2^. PMDD is denoted as a gynecological disorder in the International Classification of Diseases 11^th^ Revision (ICD-11) classification, and as a depressive disorder in the Diagnostic and Statistical Manual of Mental Disorders (DSM-5) ^8–10^.

It is theorized that an increased sensitivity to fluctuations of ovarian sex steroids during the menstrual cycle underlies PMDD^1,11–13^. Recent neuroimaging studies have also noted increased gray matter volume, altered serotonin, and altered GABA neurotransmission in PMDD^14^. There is also emerging suggestive evidence of an inflammatory component,^15–18^ with neuroinflammation serving as a potential link between neurological and peripheral responses to stressors, where increased endometrial oxidative stress and pro-inflammatory interleukins, chemokines, and cytokines interact with neurotransmitter systems of PMDD patients^1,19^.

Given that PMDD may onset in adolescence, coinciding with menarche, it is imperative to examine the developmental mechanisms of PMDD in a youth population^20^. Puberty is characterized by extreme fluctuations of gonadotropin hormone levels as menstruation establishes its cyclical pattern^21^ -puberty is a critical window to understanding hormonal sensitivity^22,23^. Furthermore, current hormonal contraception and SSRIs may pose more severe side effects in youth ^24^. Thus, identifying novel approaches to treating PMDD is crucial to mitigate both debilitating PMDD symptomology in adolescents in conjunction with especially-elevated risks associated with current treatments.

Family and twin studies suggest 35.1%^25^ to 56%^26^ genetic heritability associated with PMDD^25,27^. PMDD research has been hampered by the difficulty of pinpointing cases, which ultimately limits sample sizes and power for genome-wide association studies. To qualify as a case or control, individuals must meet PMDD DSM-5 criteria for 2-3 months of prospective menstrual symptom reporting, which eliminates those who may exhibit substantial PMDD symptomatology but do not adhere to the strict criteria. Beyond methodological constraints, sociocultural factors including the normalization of severe premenstrual symptoms, limited awareness of PMDD, and stigma surrounding menstrual and mental health may further contribute to the underestimation of PMDD prevalence. As such, to our knowledge, no large-scale PMDD genome wide association studies (GWAS) currently exist ^4,27,28^.

Few pharmacological PMDD treatments have been FDA-approved as of 2026. SSRIs have mixed efficacy, with some estimates showing 50% of those with PMDD do not experience any improvement^24^. In addition, SSRIs garner possible additional risk of suicidality when used by those aged under 18^29–31^. Considering the 45.8% incidence rate of suicidal ideations in PMDD patients, and prevalence of PMDD in adolescents that likely rivals that of those 18+, the potential exacerbation of these risks poses a significant concern^32^. The hormonal contraceptive FDA-approved to treat PMDD (Yaz, drospirenone/ethinyl estradiol), is associated with possible elevated thromboembolism risk relative to combined oral contraceptive pills with older progestins.

In this study, we derived a quantitative PMDD phenotype using data from the largest long-term study of childhood development in the United States^33^, and examined associations between this phenotype and a range of psychiatric diagnoses and symptoms. We then carried out Genome Wide Association Study (GWAS) to find single nucleotide polymorphisms (SNPs) associated with PMDD. We then applied a transcriptomic imputation method, PrediXcan, to impute genetically regulated gene expression (GREX) associated with PMDD, highlighting genes and tissues of interest. Finally, we performed genomics-informed drug repurposing to find candidate compounds for PMDD treatment.

## Methods

### PMDD Phenotype Construction in ABCD

Key PMDD diagnostic criteria (DSM-5, ICD-10) ^34^ include:

I. Mood swings and/or irritability and/or depressed mood and/or anxiety
II. Lethargy and/or joint pain and/or overeating and/or hypersomnia and/or breast tenderness and/or swelling and/or concentration issues and/or forgetfulness
III. Significant impairment personal family social educational functioning
IV. Symptoms cannot be better explained by a psychiatric diagnosis

PMDD diagnosis is not directly measured or assessed in the Adolescent Brain Cognitive Development study (ABCD). Therefore, we used child (participant) and parent responses to questions included as part of the Kiddie-Structured Assessment for Affective Disorders and Schizophrenia (K-SADS), Pubertal Development Scale, and the ABCD pain questionnaire, to ascertain PMDD (Table S1). Criteria involving checking whether symptoms fall during luteal phase of the menstrual cycle, and whether they persist for a sufficient number of cycles, are not possible to directly investigate in ABCD.

In this study we constructed a PMDD phenotype score (PMDD_Score_) using a simple sum of diagnostic criteria met. Specifically, we sum of select KSADS ‘present’ symptom severity (both parental and youth questionnaires), premenstrual symptom severity, degree to which premenstrual symptoms interfere with daily life, and +1 to phenotype value if pain is present in last month (see Table S1).

We applied exclusions as follows: (i) cis males, (ii) pre-menarchal females, (iii) those reporting use of hormonal contraceptives. Individuals meeting these criteria were defined as follows:

i. Cisgender males. Sex was defined using the Gender, Identity and Sexual Health questionnaire (‘gish_y_gi’) data across all waves, as answered by participants (youths, ‘y’), with ‘male’ defined as at least one answer of ‘male’ to ‘kbi_sex_assigned_at_birth’ question, and no ‘swapping’ of this answer (male-to-female) over the waves. This definition accounts for the fact many participants are asked this question repeatedly across waves but often leave this blank (‘NA’) even if they have answered in a previous year.
ii. Pre-menarchal females. Pre-menarche was defined as absence of any ‘Yes’ answer to question ‘pds_f5_y’ in questionnaire ph_y_pds in all years up to the 3rd follow up year.
iii. Use of hormonal contraception. Individuals answering “yes” to use of hormonal birth control (question ‘menstrualcycle4_y’ in ph_y_pds) in year 3.

Of 10,336 ABCD participants with available information for each phenotype component and exclusion criterion, 7,431 were excluded and 2,905 were retained. 2,337 had available genetic information that passes QC. 1,781 have a non-zero PMDD_Score_ (range 1-7, Table 1, Fig.1).

**Figure 1:**
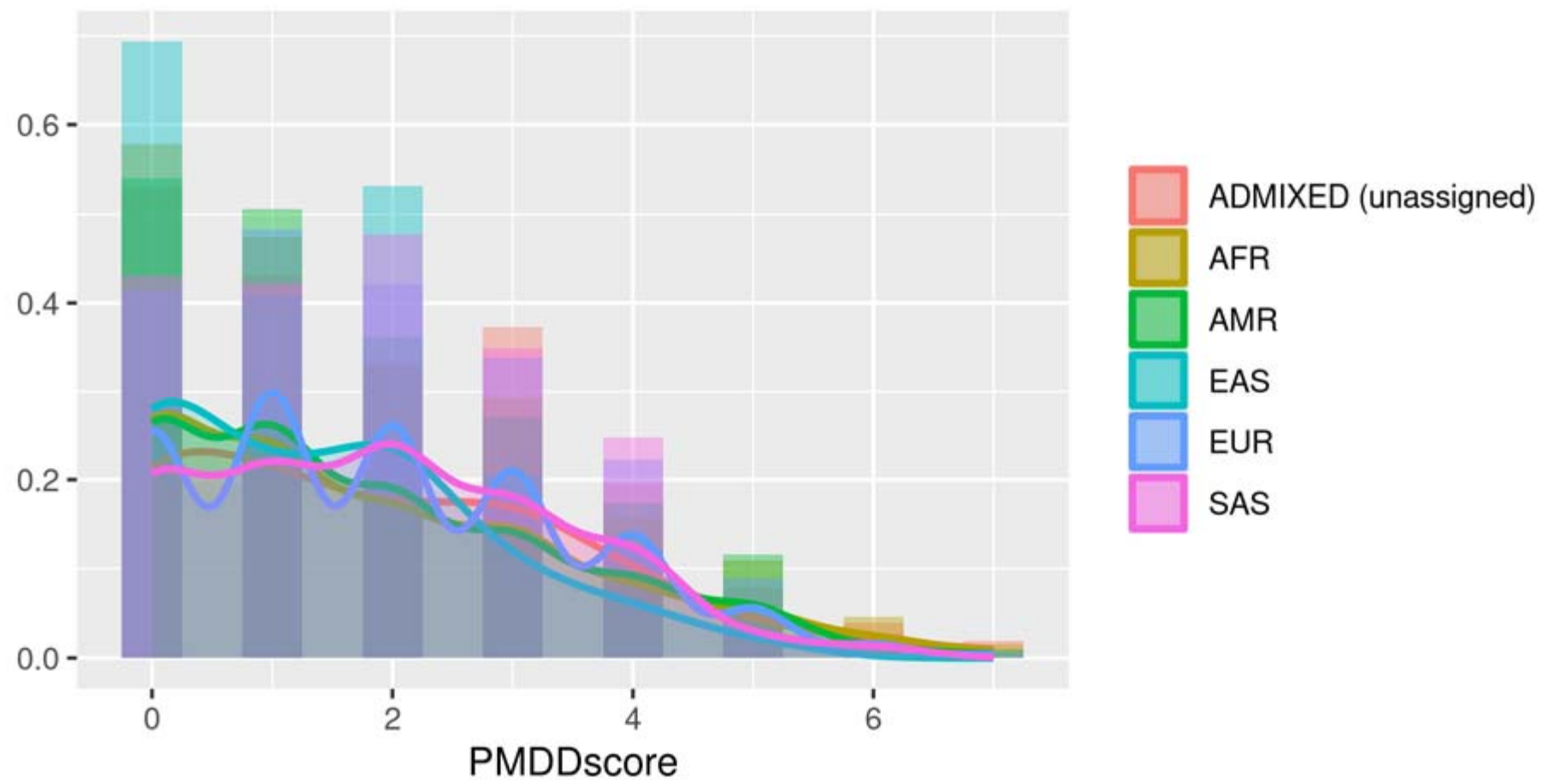
PMDD_score_ distribution across 2337 ABCD participants.

**Table 1:**
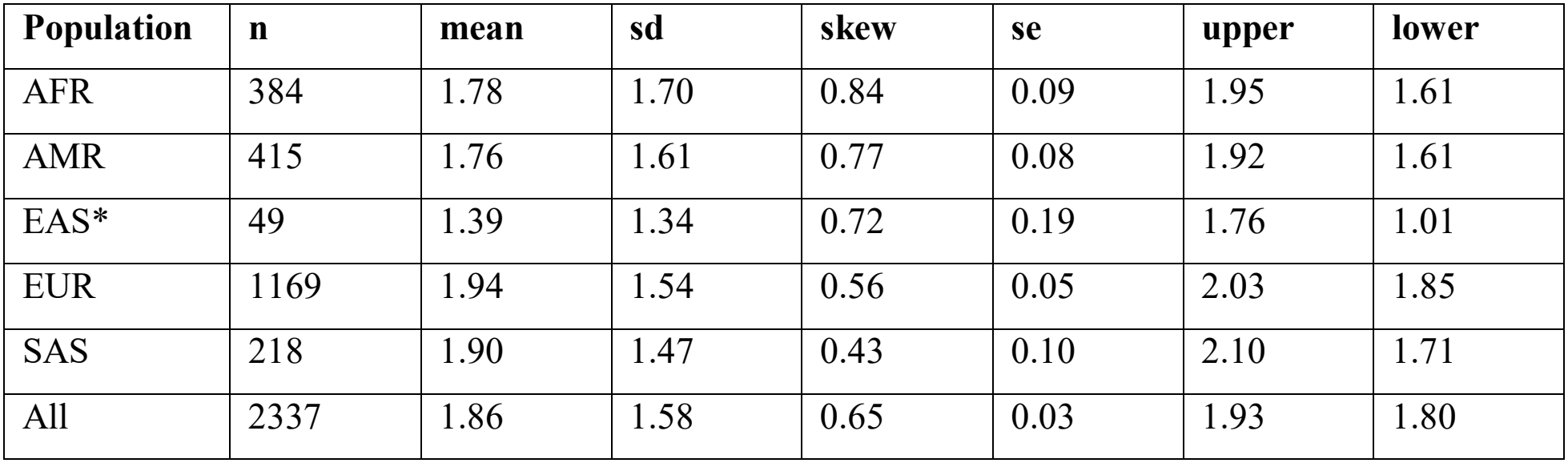
Summary of PMDD_score_ values. * Population too small for GWAS. Genetic ancestry group acronyms: AFR = African, AMR = American admixed, EAS = East Asian, EUR = European, SAS = South Asian. Note these groups correspond to 1000 Genomes v3 superpopulations.

### Relationships between psychiatric diagnoses and PMDD_Score_

We tested for associations between PMDD_Score_ and 21 current psychiatric diagnoses using R ‘glm’, with diagnoses identified using the most closely age-matched KSADS data (mh_p_ksads_ss, Y2), including all 2,905 participants with PMDD_Score_ data. Analyses were adjusted for age. Exclusion criteria for KSADS diagnoses items included: (i) > x% missing answers; (ii) no diagnostic variance (ie, all participants give the same answer). In total, 15 items were excluded.

#### Genetic Analyses

ABCD blood and saliva samples were genotyped using Affymetrix Axiom Smokescreen Array and imputed using TOPMED as part of the ABCD study, described in detail elsewhere^35^.

#### Genotype QC

Genetic data quality control (QC) and GWAS was carried out using PLINK 1.9 and 2.0 and R 4.4.1.

##### Ancestry assignment

We assigned ABCD participants to genetic ancestry groups using 1000 Genomes reference data, version 3 (1000Gv3)^36^. For both ABCD and 1000Gv3, we removed non-standard contigs and chromosomes, filtered for MAF (> 0.01), sample missingness (< 0.02), genotype missingness (< 0.05), Hardy-Weinberg equilibrium (p < 10^-6), as well as removing multiallelic variants (non-SNPs) and duplicate variants. We removed regions of long-range linkage disequilibrium (LD) (from reference file available as part of plinkQC package^37^). We LD-pruned these variants using --indep-pairwise 500 5 0.2 and removed related samples (3^rd^ degree relatives or closer) using --king-cutoff 0.0884, and retained overlapping SNPs across both datasets.

Using R package flashpca^38^, we calculated genetic principal components for both datasets and confirmed ABCD ancestry using visual assessment of plotted genetic principle components (PCs). 102 individuals were unassigned.

Following ancestry assignment, subsequent analyses were conducted in each ancestry specific cohort separately, and ancestry-specific summary statistics meta-analysed. East Asian (EAS) cohort was too small for meaningful inclusion in GWAS (N = 49).

##### Individual and SNP QC

Remaining QC was applied to ABCD within-ancestry. MAF, HWE, missingness, relatedness filters were applied as previously described. We filtered for autosomal heterozygosity (F values >= 3 SDs outside the mean where F is calculated using PLINK --het). Sex-gender mismatch was filtered for by comparing results of PLINK --impute-sex and gish sex assigned at birth information, with mismatches removed. The final N of SNPs included in GWAS analyses varied by ancestry group (Table S2).

##### Genome-wide association testing

GWAS was run separately for each genetic ancestry group using PLINK2.0 --glm, with age and genetic-ancestry-group-specific number of genetic principal components as covariates. The first 50 PCs were obtained from PCA analysis using PLINK for each ancestry group, and the number of PCs required to explain at least 90% of genetic variance were retained.

##### Meta-analysis

GWAS summary statistics were meta-analysed across genetic ancestry groups using METAL^39^, including all SNPs across all ancestries. Heterogeneity in effect sizes was assessed using METAL ‘ANALYZE HETEROGENEITY’ option.

### Relationships between polygenic risk for suicidality, psychotic depression, premenstrual syndrome, and PMDD phenotype

We calculated polygenic risk scores (PRS) for suicidality (suicidal ideation or attempt)^40^, psychotic depression (severe depression accompanied by psychotic symptoms, FinnGen endpoint)^41^, and premenstrual syndrome^42^ in ABCD participants, using publicly available genome wide association study (GWAS) summary statistics and using PRS-CS^43^. For all summary statistics, we removed ambiguous (palindromic) and duplicate SNPs, and SNPs with a low minor allele frequency (*MAF* < 0.01)^43,44^, before running PRS-CS. We then used PLINK --score and R function ‘scale’ to prepare and scale PRS values.

We used linear regression to test for associations between polygenic scores for suicidality, premenstrual syndrome, psychotic depression, and PMDD_Score_ in ABCD participants assigned to EUR ancestry group, with age as a covariate.

### Imputation of Genetically-Regulated Gene Expression

We used transcriptomic imputation (TI) to impute genetically-regulated gene expression (GREX) for ABCD participants using PrediXcan^45,46^ and publicly available predictor models for 49 GTEx tissues and three cell types (PBMC, T cells, monocytes). Since ancestry-specific matching of predictor models has been shown to increase power and accuracy in non-European cohorts^47^, we used ancestry-specific cell type models. Specifically, we used cell type models labelled ‘Hispanic’, ‘African’, and ‘European’ for our AMR, AFR, and EUR groups, respectively.

For each tissue or cell type, we tested for significant association between GREX and PMDD_Score_ within genetic ancestry groups with adjustment for genetic PCs (the same number of PCs as were adjusted for in GWAS analyses per ancestry subgroup), and meta-analyzed gene-tissue associations across ancestries using a fixed-effects meta-analysis with Inverse Variance Weighting (IVW) using software METAL.

We applied two threshold levels of multiple-testing correction to our meta-analysed results; within-tissue Bonferroni correction (0.05/N genes tested in tissue), and an experiment-wide correction (0.05/ N total tests across all tissues) (Table S4).

### Connectivity Map Analysis

We used the Connectivity Map (CMap L1000) resource, a collection of drug perturbation-associated gene expression patterns (signatures), to search for potential drug repurposing candidates^48^. We first took gene-tissue results with PMDD_score_-associated meta-analysis GREX at p < tissue-wide p threshold x 150 (‘nominal’ significance), removed findings where direction of effect was both negative and positive across tissues for the same gene, and retained findings with Het p > 0.05 (consistent across ancestry groups in meta-analysis). This resulted in a set of 87, 45 upregulated and 42 downregulated PMDD_score_ genes. We then selected ‘compound’ perturbagens that showed a CMap score of less than −90 (i.e., only 10% of reference CMap gene sets are more dissimilar to the index perturbagen signature).

## Results

### Suicidal ideation and self-injurious behavior are associated with PMDD_score_

We calculated PMDD_Score_ for 2337 individuals in ABCD. PMDD phenotype values (0-7) showed an overall mean of 1.86, and tended to be right-skewed (i.e., most participants had a PMDD_score_ value closer to zero). There were no significant differences in PMDD_score_ between genetic ancestry groups (Table 1).

Several aspects of suicidal ideation (active intent, active & nonspecific, active with a plan, and passive) were significantly (P_fdr_ < 0.05) associated with increasing PMDD_score_. Aborted suicide attempt was also significantly associated with PMDD_score_, while ‘attempt’ was not. Psychiatric and developmental disorder diagnoses including generalized anxiety disorder, ADHD, and OCD, and symptoms such as sleep problems and delusions were not significantly associated with PMDD_score_ (Table 2).

**Table 2:** Associations between K-SADS present symptoms and diagnoses and PMDD_Score_. P_fdr = FDR-adjusted p value.

| **var_name** | **var_label** | **N** | **Z** | **raw P** | **p_fdr** |
|---|---|---|---|---|---|
| ksads_23_949_p | Suicidal ideation, Active intent | 2256 | 4.33 | 1.53x10<sup>-05</sup> | 3.21 x10<sup>-04</sup> |
| ksads_23_951_p | Preparatory Actions toward imminent Suicidal behavior | 2256 | 4.07 | 4.79x10<sup>-05</sup> | 5.03 x10<sup>-04</sup> |
| ksads_23_945_p | SelfInjurious Behavior without suicidal intent | 2256 | 3.67 | 2.51 x10<sup>-04</sup> | 1.76 x10<sup>-03</sup> |
| ksads_23_947_p | Suicidal ideation Active nonspecific | 2256 | 3.49 | 4.87 x10-04 | 2.04 x10<sup>-03</sup> |
| ksads_23_948_p | Suicidal ideation Active method | 2256 | 3.5 | 4.79 x10<sup>-04</sup> | 2.04 x10<sup>-03</sup> |
| ksads_23_950_p | Suicidal ideation Active plan | 2256 | 3.43 | 6.22 x10<sup>-04</sup> | 2.18 x10<sup>-03</sup> |
| ksads_23_946_p | Suicidal ideation Passive | 2256 | 3.35 | 8.26 x10<sup>-04</sup> | 2.48 x10<sup>-03</sup> |
| ksads_23_953_p | Aborted Attempt | 2256 | 2.95 | 3.19 x10<sup>-03</sup> | 8.36 x10<sup>-03</sup> |
| ksads_10_869_p | Generalized Anxiety Disorder (F41.1) | 2256 | 2.11 | 3.53 x10<sup>-02</sup> | 8.24 x10<sup>-02</sup> |
| ksads_11_917_p | Obsessive-Compulsive Disorder (F42) | 2256 | 1.84 | 6.66 x10<sup>-02</sup> | 1.40 x10<sup>-01</sup> |
| ksads_14_853_p | Attention-Deficit/Hyperactivity Disorder | 2263 | 1.7 | 8.94 x10<sup>-02</sup> | 1.50 x10<sup>-01</sup> |
| ksads_22_969_p | Sleep Problems | 2256 | 1.68 | 9.27 x10<sup>-02</sup> | 1.50 x10<sup>-01</sup> |
| ksads_4_828_p | Delusions | 2256 | 1.69 | 9.13 x10<sup>-02</sup> | 1.50 x10<sup>-01</sup> |
| ksads_23_954_p | Suicide Attempt | 2256 | 1.29 | 1.97 x10<sup>-01</sup> | 2.75 x10<sup>-01</sup> |
| ksads_4_826_p | Hallucinations | 2256 | 1.33 | 1.84 x10<sup>-01</sup> | 2.75 x10<sup>-01</sup> |

### Genome wide association analysis identifies sub-threshold loci

We performed a GWAS of PMDD_Score_ across 2186 genotyped individuals in ABCD (Table S2), analyzing each ancestry specific cohort individually and meta-analysing using an inverse-variance approach in METAL. Genomic inflation factor values for each GWAS and GWAS meta-analysis are all acceptable and indicate minimal inflation due to polygenicity and/or population stratification (Figure 2). Although we did not observe any genome-wide significant associations, we identified two loci reaching p<1×10^-6^, on chromosome 8 (lead SNP rs76993047, p=1.76×10^-7^) and chromosome 2 (lead SNP rs34606309, p=8.69×10^-7^) (Table 3, Table S3).

**Figure 2:**
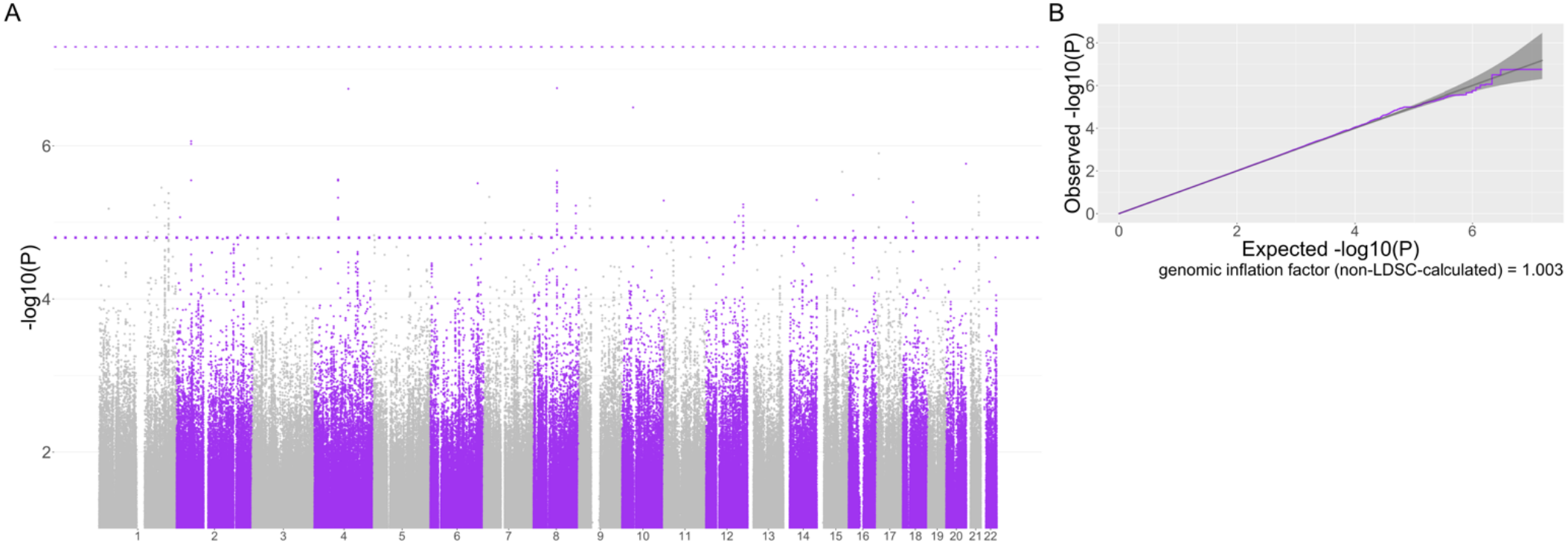
PMDD GWAS meta-analysis identifies two sub-threshold loci. A: Manhattan. Dotted horizontal line = genome-wide significance threshold. B: QQ.

**Table 3:** PMDD_score_ GWAS meta-analysis nominal SNPs. SNPs associated with PMDD_score_ at p < 5 x 10^-6^

| **CHROM** | **POS** | **MarkerName** | **Allele1** | **Allele2** | **Z** | **P-value** | **Direction** | **HetPVal** |
|---|---|---|---|---|---|---|---|---|
| 7 | 17751092 | chr7:17751092 | t | g | 4.58 | 4.65E-06 | ++++ | 0.4396 |
| 8 | 74987199 | rs10957744 | a | c | -4.64 | 3.38E-06 | --+- | 0.4178 |
| 17 | 6274330 | rs111593544 | t | g | -4.85 | 1.25E-06 | ?-?? | 1 |
| 4 | 75920496 | rs112325958 | t | g | 4.68 | 2.84E-06 | ?+?? | 1 |
| 4 | 75919755 | rs113224732 | t | g | 4.69 | 2.76E-06 | ?+?? | 1 |
| 15 | 81293624 | rs11637883 | t | c | -4.74 | 2.18E-06 | ---- | 0.4312 |
| 1 | 200163259 | rs12091338 | t | c | 4.64 | 3.52E-06 | ?+?? | 1 |
| 6 | 151217794 | rs144740033 | t | c | 4.67 | 3.08E-06 | ?+?? | 1 |
| 10 | 35198887 | rs145103989 | t | c | 5.11 | 3.15E-07 | +??? | 1 |
| 8 | 75015695 | rs28567420 | a | c | 4.74 | 2.10E-06 | ++-+ | 0.134 |
| 8 | 74984824 | rs28669056 | a | g | -4.68 | 2.96E-06 | --+- | 0.4268 |
| 9 | 35533196 | rs34144036 | a | g | 4.57 | 4.81E-06 | +?++ | 0.4585 |
| 2 | 46137548 | rs34606309 | t | c | -4.92 | 8.69E-07 | ---- | 0.4894 |
| 1 | 222895962 | rs35538644 | a | g | 4.61 | 4.15E-06 | ++++ | 0.9706 |
| 2 | 46126001 | rs35744969 | a | c | -4.90 | 9.44E-07 | --+- | 0.2224 |
| 8 | 75038582 | rs60736796 | a | g | 4.61 | 4.07E-06 | ++-+ | 0.2034 |
| 20 | 63366549 | rs62206949 | t | g | -4.78 | 1.71E-06 | ---- | 0.5107 |
| 2 | 46136405 | rs67087783 | t | c | -4.68 | 2.82E-06 | --+- | 0.2573 |
| 8 | 74998021 | rs7004616 | a | t | -4.66 | 3.08E-06 | ---- | 0.6359 |
| 8 | 74982466 | rs7017893 | t | c | 4.62 | 3.79E-06 | ++++ | 0.7441 |
| 21 | 39913803 | rs7279830 | a | c | -4.59 | 4.50E-06 | ---- | 0.8353 |
| 16 | 14382649 | rs7405042 | t | c | 4.59 | 4.39E-06 | +?++ | 0.04512 |
| 4 | 75913271 | rs74920943 | t | c | 4.58 | 4.76E-06 | ?+?? | 1 |
| 4 | 108829628 | rs76388118 | a | g | 5.22 | 1.80E-07 | +?++ | 0.6646 |
| 4 | 75919996 | rs76986990 | a | g | 4.69 | 2.76E-06 | ?+?? | 1 |
| 8 | 74982272 | rs76993047 | a | g | -5.22 | 1.76E-07 | ---- | 0.6037 |
| 4 | 75920362 | rs77500138 | a | g | 4.68 | 2.84E-06 | ?+?? | 1 |
| 8 | 74997176 | rs78924644 | a | g | 4.62 | 3.83E-06 | ++++ | 0.8089 |
| 4 | 75920279 | rs78926176 | a | c | 4.68 | 2.84E-06 | ?+?? | 1 |
| 1 | 223038050 | rs946512 | a | g | 4.60 | 4.18E-06 | +?++ | 0.3734 |
| 17 | 6262281 | rs9905767 | t | c | -4.69 | 2.70E-06 | ?-?? | 1 |

Polygenic risk scores for suicidality, premenstrual syndrome, and psychotic depression were not significantly associated with PMDD phenotype (p > 0.05) (Table 4). Effect estimates were positive and overlapped amongst the three PRS traits.

**Table 4:** Associations between psychiatric-trait PRS and PMDD_score._

| **PRS trait** | **GWAS source** | **N** | **estimate** | **se** | **p** |
|---|---|---|---|---|---|
| PMS | FinnGen endpoint<sup>42</sup> | 1169 | 0.024 | 0.045 | 0.59 |
| Suicide | Zhou et al 2018, PheCode 297<sup>40</sup> | 1169 | 0.029 | 0.045 | 0.52 |
| Psychotic depression | FinnGen endpoint<sup>41</sup> | 1169 | 0.02 | 0.045 | 0.65 |

### Transcriptomic Imputation analysis identifies genes associated with PMDD_Score_

We performed transcriptomic imputation using PrediXcan to identify genes and tissues associated with PMDD_Score_. We identified 9 gene-tissue associations reaching tissue-specific significance (Table 5) including three unique genes: NEDD4 (across 7 tissues, p<4.4×10^-6^), PTPRF (PBMC, p=2.21×10^-5^), and DNAH10 (Hippocampus, p=1.42×10^-6^). All associations for NEDD4 and PTPRF were negative; i.e., increased predicted expression of the gene was associated with lower PMDD_Score_, while DNAH10 was significantly positively associated; i.e., increased predicted expression of DNAH10 in Hippocampus was associated with higher PMDD_Score_.

**Table 5:** PMDDscore GREX for tissue-wide significant results. Direction = direction of effect (- or +) across ancestries included in meta-analysis. Order of ancestries: EUR, SAS, AMR, AFR, EAS.

| **gene** | **tissue** | **Z** | **P-value** | **Direction** | **Het PVal** |
|---|---|---|---|---|---|
| NEDD4 (ENSG00000069869.15) | Adipose Visceral Omentum | -6.07 | 1.26x10<sup>-09</sup> | -+--- | 0.25 |
|  | Heart Atrial Appendage | -6.03 | 1.63 x10<sup>-09</sup> | -+--- | 0.50 |
|  | Adipose Subcutaneous | -5.89 | 3.92 x10<sup>-09</sup> | ----- | 0.39 |
|  | Heart Left Ventricle | -5.89 | 3.92 x10<sup>-09</sup> | ----- | 0.39 |
|  | Lung | -5.11 | 3.21 x10<sup>-07</sup> | -+--- | 0.056 |
|  | Thyroid | -4.74 | 2.15 x10<sup>-06</sup> | ----- | 0.61 |
|  | Breast Mammary Tissue | -4.59 | 4.44 x10<sup>-06</sup> | -+--- | 0.15 |
| PTPRF (ENSG00000143847.00) | PBMC | -4.24 | 2.21 x10<sup>-05</sup> | -?--? | 0.48 |
| DNAH10 (ENSG00000197653.15) | Brain Hippocampus | 4.82 | 1.42 x10<sup>-06</sup> | +++++ | 0.40 |

### Three compounds identified as drug repurposing targets for PMDD treatment

Three compounds were found to be significantly dissimilar (score < −90) to PMDD_score_ gene expression signature to be considered for drug repurposing (Table 6).

**Table 6:** Compound perturbagens significantly (score < −90) dissimilar to PMDD_score_ signature.

| Name | Description | Score |
|---|---|---|
| proscillaridin | ATPase inhibitor | -90.73 |
| SA-792574 | Microtubule inhibitor | -96.65 |
| 4-(2-Amino-ethyl)-benzenesulfonamide | carbonic anhydrase inhibitor | -97.15 |

These were proscillaridin, an ATPase inhibitor, SA-792574, a microtubule inhibitor, and 4-(2-Amino-ethyl)-benzenesulfonamide, a carbonic anhydrase inhibitor. Drugs/compounds with mechanism of action as an ATPase inhibitor can be used in managing atrial fibrillation or heart failure (cardiac glycosides such as proscillaridin), or GERD (proton pump inhibitors e.g., omeprazole), those with microtubule inhibiting activity are used in cancer treatment, anti-fungals, and gout. Drugs and compounds inhibiting carbonic anhydrase are often used to regulate fluid balance and pressure throughout the body^49^. A score of −90 or lower indicates less than 10% of the entire CMap L1000 resource is likely to be more dissimilar (in terms of gene expression effects) to PMDD_score_.

## Discussion

Our study represents the first genome-wide association and transcriptomic imputation study of PMDD. As PMDD diagnosis is not directly assessed in the ABCD study, and to significantly increase power to find trait-associated SNPs, we derived a quantitative score phenotype (PMDD_score)_. PMDD diagnosis is commonly significantly delayed relative to symptom onset in adults - it is plausible that similar delay occurs in menstruating adolescents, further reinforcing benefits of using a derived quantitative phenotype that captures more information about potential sub-clinical PMDD/ as-yet-undiagnosed PMDD.

### Heightened risk of suicidal ideation and self-injury are associated with the PMDD phenotype in adolescents

When examining phenotype-level associations between the PMDD phenotype and the Kiddie-Structured Assessment for Affective Disorders and Schizophrenia (K-SADS) Present diagnoses, we identified most significant associations in active intent of suicidal ideation (p = 1.53×10^-5^), preparatory actions toward imminent suicidal behavior (p = 4.79 ×10^-5^), and self-injurious behavior without suicidal intent (p = 2.51×10^-4^). Additional components of suicidal ideation, including non-specific active ideation, method-related ideation, and passive ideation also showed significant associations, suggesting a broad elevation in suicidal thoughts and behaviors among individuals with a higher PMDD_score_.

Suicidality has previously been implicated in studies of premenstrual dysphoric disorder, particularly with respect to suicidal ideation, suicidal plans, and suicidal attempts^28,32,50^. Together, these findings reinforce growing evidence that PMDD-related symptom patterns may represent an essential clinical context for identifying individuals at risk for suicidal thoughts and behaviors^51^. Furthermore, the association with non-suicidal self-injury suggests that maladaptive coping behaviors may be elevated in individuals with this phenotype.

### One variant on chromosome 8 is associated with PMDDscore at nominal significance

GWAS meta-analyses across ancestries identified a top locus reaching p<1×10^-6^, on chromosome 8 (lead SNP rs76993047, p=1.76×10^-7^) which showed consistent effects across ancestry groups (Table S3, Hetp > 0.6). Genomic inflation factor value for GWAS meta-analysis indicates minimal inflation due to population structure and/or polygenicity. In total 424 SNPs were associated with PMDD_score_ at p < 5×10^-5^ (Table S3), and 31 at p < 5×10^-6^ (Table 4).

### Implications of polygenic risk scores for PMDD phenotype

Polygenic risk scores (PRS) for premenstrual syndrome, suicidality, and psychotic depression were not significantly associated with PMDD_score_ (p > 0.05) in ABCD participants. This lack of association likely reflects sample size constraints (N = 1169 ABCD participants), rather than a true lack of genetic correlations. Additionally, the PRS were derived from GWAS conducted primarily in adult mixed-sex populations, whereas the retained ABCD subsample consists of female adolescents, which may reduce predictive validity. As such, the absence of significant PRS associations should be interpreted cautiously and may reflect current limitations in design of available GWAS and target sample sizes, developmental differences between discovery and target samples, and sex-specific aspects of PMDD-related genetic risk^1,4,28^.

### Genetically regulated gene expression in premenstrual dysphoric disorder gives insight into underlying pathophysiology

By applying transcriptomic imputation analyses via PrediXcan, we obtained genetically-regulated gene-tissue expression associated with PMDD_score_ (PMDD-GREX) that provide insights into our mechanistic understanding of PMDD. Through this method, we were able to identify novel tissue-wide associations ^[4,11,35,36,49]^.

### Genetically regulated gene expression findings are found in mostly non-brain tissue

Only one gene has risk-increasing GREX associated with PMDD_score_ (DNAH10), and this gene is also the only one with significant PMDD_score_-GREX in brain (hippocampus). The other gene findings show a protective effect (negative association with PMDD_score_), and are outside of the brain across a range of different tissues and cells. Genes identified have previous associations with psychiatric and neurodevelopmental disorders including schizophrenia (PTPRF^54^, NEDD4^55^), ADHD (PTPRF^56–58^, NEDD4^59^), and major depression (NEDD4^60,61^). Aside from psychiatric and neurodevelopmental disorders, mutations in NEDD4 have been found in Liddle Syndrome 1 (rare form of salt-sensitive hypertension) and Charcot Marie Tooth disease type 1c (disorder of hereditary demyelinating motor and sensory neuropathy).

NEDD4 paralog NEDD4L SNPs previously associated with essential hypertension. Variants in DNAH10 have been previously associated with CFHR5 plasma level, a venous thromboembolism (VTE) biomarker^62^, and DNAH10 mutations can lead to primary ciliary dyskinesia^63^. Previous studies have also indicated premenstrual disorder diagnosis to be associated with higher rates of cardiovascular disease, even when accounting for other risk-increasing conditions and hormonal contraception use^64^.

Taken together, these results highlight points of overlap in PMDD physical and psychiatric symptoms; severe bloating may be related to fluid balance and cardiovascular-related mechanisms, and gene findings shared with ADHD could partially contribute to concentration issues that may mirror those seen in ADHD. They also suggest further avenues of study, particularly into whether those with PMDD represent a particularly vulnerable population in terms of cardiovascular disease, and how this may affect prescribing hormonal contraceptives with third-generation progestins (which carry elevated thromboembolism risk relative to older progestins) in this population.

### Candidate drug targets may mediate premenstrual dysphoric disorder

Given the complex etiology of PMDD, the discovery of therapeutic targets remains a primary interest^15,65^. Through Connectivity Map analyses, we identified three candidate drugs with therapeutic potential that target upregulated PMDD-GREX. Proscillaridin is a cardiac glycoside (compound with strong effect on cardiac muscle) with a narrow therapeutic window most often used in cancer treatment^66^, SA-792574 is used for its cytotoxic properties in cancer treatment but was also recently identified as a repurposing target for endometriosis treatment^67^, and 4-(2-Amino-ethyl)-benzenesulfonamide is a compound used in sulfonylurea antidiabetic drug production and that has been shown to have inhibitory effects on embryo implantation in rodents^68^. Other carbonic anhydrase inhibitors have been associated with improvement in treatment of SSRI-resistant PMDD in a small cohort^69^.

Although a substantial body of research links central nervous system inflammation to risk of both premenstrual syndrome (PMS) and PMDD, few drugs beyond SSRI’s have been extensively utilized to mitigate potential inflammatory pathways in PMDD. Serotonin-enhancing treatments have been shown to modulate the 5-HT-KYN pathway, which is tied to inflammatory responses due to tryptophan degradation^[60–62]^. However, given the heterogenous efficacy of SSRIs, oftentimes exacerbating mood-related symptoms and causing additional risk of suicidality in youth patients^[19–23]^, it is exceedingly urgent to identify alternative therapeutic strategies. Through our analyses, we present novel treatment targets that similarly serve to regulate inflammatory pathways in PMDD with potential for future clinical trials.

### Limitations

When interpreting the results of this study, various limitations must be considered. Although we aimed to approximate PMDD as closely as possible, certain diagnostic criteria, such as the requirement that symptoms are not better explained by another psychiatric disorder, could not be fully implemented. As a result, the phenotype may capture broader PMDD symptomatology rather than strictly defined PMDD.

Our sample size is limited for genetic analyses, particularly for genome-wide association studies (GWAS). Several ancestry-specific analyses were underpowered, with the East Asian (EAS) subgroup (n = 49) too small to yield stable GWAS estimates, ultimately reducing the ability to detect small-effect variants typical of complex traits. However, to address this constraint, our application of transcriptomic imputation method PrediXcan improves power by aggregating genetic effects at the gene level. The portability of transcriptomic prediction models across ancestry groups represents an additional consideration. While expression quantitative trait loci (eQTL)-based models show some cross-population portability, differences in linkage disequilibrium structure and allele frequencies may reduce prediction accuracy in non-European ancestry groups^72,73^ To address this, we applied ancestry-matched predictor models for T cells, monocytes, and PBMCs, and performed PrediXcan within-ancestry with adjustment for genetic PCs, followed by meta-analysis.

### Conclusions

We conducted the first study that carries out transcriptomic imputation to impute GREX associated with PMDD in an adolescent population, providing insights into the mechanistic understanding of PMDD. Our identified PMDD-associated GREX suggest potential links between PMDD cardiac and blood pressure-related disease, neurotransmitter release and synapse formation, and SSRI response. Additionally, we identified potential drug candidates that may mediate PMDD, which could contribute to addressing several limitations of currently approved pharmacological treatments, including the variable efficacy and potential risks of SSRIs in youth populations^1,28^ and thromboembolism risk in hormonal treatments^74^.

## Data Availability

All data produced in the present study are available upon reasonable request to the authors

## List of abbreviations

PMDD: premenstrual dysphoric disorder
GWAS: genome wide association study
SSRI: selective serotonin reuptake inhibitors
GREX: genetically regulated gene expression
BPD: borderline personality disorder
MDD: major depressive disorder
PMS: premenstrual syndrome
ICD-11: International Classification of Diseases (11^th^ revision)
ICD-10: International Classification of Diseases (10^th^ revision)
DSM-5: Diagnostic and Statistical Manual of Mental Disorders (5^th^ ed)
FDA: Food and Drug Administration
SNP: single nucleotide polymorphism
ABCD: Adolescent Brain Cognitive Development Study
K-SADS: Kiddie Schedule for Affective Disorders and Schizophrenia
QC: quality control
MAF: minor allele frequency
LD: linkage disequilibrium
PC: principal component
EAS: East Asian
AMR: admixed American
AFR: African
EUR: European
HWE: Hardy-Weinberg equilibrium
PRS: polygenic risk score
TI: transcriptomic imputation
PBMC: peripheral blood mononuclear cells
IVW: inverse-variance weighted
ADHD: attention-deficit hyperactivity disorder

## Declarations

### Ethics approval and consent to participate

all ABCD participants under consent for original study (ABCD). No ethics approval required for our analyses of de-identified data, our approved ABCD 5.1 DAR IDs are 14902 (2023-2024), 18421 (2024-2025) and 22772 (2025-2026).

### Consent for publication

Not applicable.

Availability of data and materials: access to individual-level ABCD data requires submission of data request to the ABCD study. Upon publication we will make PMDD GWAS meta-analysis summary statistics and PrediXcan meta-analysis summary statistics on Zenodo for public download.

### Author’s contributions

LMH, KJAJ & KD conceived study idea, KD, JC, and KJAJ performed analyses, KD, KJAJ, and LMH performed interpretation, all authors contributed to manuscript writing and review, LMH is PI of ABCD 5.1 data access.

## Acknowledgements

Not applicable.

## References

1. Modzelewski S, Oracz A, Żukow X, Iłendo K, Śledzikowka Z, Waszkiewicz N. Premenstrual syndrome: new insights into etiology and review of treatment methods. Front Psychiatry. 2024;15. doi:10.3389/fpsyt.2024.1363875

2. Cary E, Simpson P. Premenstrual disorders and PMDD - a review. Best Practice & Research Clinical Endocrinology & Metabolism. 2024;38(1):101858. doi:10.1016/j.beem.2023.101858

3. Reilly TJ, Patel S, Unachukwu IC, et al. The prevalence of premenstrual dysphoric disorder: Systematic review and meta-analysis. Journal of Affective Disorders. 2024;349:534–540. doi:10.1016/j.jad.2024.01.066

4. Mishra S, Elliott H, Marwaha R. Premenstrual Dysphoric Disorder. In: StatPearls. StatPearls Publishing; 2024. Accessed September 24, 2024. http://www.ncbi.nlm.nih.gov/books/NBK532307/

5. Wu M, Liang Y, Wang Q, Zhao Y, Zhou R. Emotion Dysregulation of Women with Premenstrual Syndrome. Sci Rep. 2016;6(1):38501. doi:10.1038/srep38501

6. Bains N, Abdijadid S. Major Depressive Disorder. In: StatPearls. StatPearls Publishing; 2024. Accessed September 25, 2024. http://www.ncbi.nlm.nih.gov/books/NBK559078/

7. Chapman J, Jamil RT, Fleisher C, Torrico TJ. Borderline Personality Disorder. In: StatPearls. StatPearls Publishing; 2024. Accessed September 25, 2024. http://www.ncbi.nlm.nih.gov/books/NBK430883/

8. Schroll JB, Lauritsen MP. Premenstrual dysphoric disorder: A controversial new diagnosis. Acta Obstet Gynecol Scand. 2022;101(5):482–483. doi:10.1111/aogs.14360

9. ICD-11 for Mortality and Morbidity Statistics. Accessed September 25, 2024. https://icd.who.int/browse/2024-01/mms/en#1526774088

10. Reid RL. Table 1, Diagnostic Criteria for Premenstrual Dysphoric Disorder (PMDD). January 23, 2017. Accessed September 25, 2024. https://www.ncbi.nlm.nih.gov/books/NBK279045/table/premenstrual-syndrom.table1diag/

11. Dubey N, Hoffman JF, Schuebel K, et al. The ESC/E(Z) complex, an effector of response to ovarian steroids, manifests an intrinsic difference in cells from women with premenstrual dysphoric disorder. Mol Psychiatry. 2017;22(8):1172–1184. doi:10.1038/mp.2016.229

12. Hantsoo L, Payne JL. Towards understanding the biology of premenstrual dysphoric disorder: From genes to GABA. Neurosci Biobehav Rev. 2023;149:105168. doi:10.1016/j.neubiorev.2023.105168

13. Donnelly AP. New evidence helps to explain premenstrual dysphoric disorder. Nat Mental Health. 2023;1(3):160–160. doi:10.1038/s44220-023-00035-x

14. Dubol M, Epperson CN, Lanzenberger R, Sundström-Poromaa I, Comasco E. Neuroimaging premenstrual dysphoric disorder: A systematic and critical review. Frontiers in Neuroendocrinology. 2020;57:100838. doi:10.1016/j.yfrne.2020.100838

15. Tiranini L, Nappi RE. Recent advances in understanding/management of premenstrual dysphoric disorder/premenstrual syndrome. Fac Rev. 2022;11:11. doi:10.12703/r/11-11

16. Yang Y, Gong T, Camargo CA, Valdimarsdóttir UA, Bertone-Johnson E, Lu D. Childhood asthma, allergies and risk of premenstrual disorders in young adulthood. Nat Mental Health. 2023;1(6):410–419. doi:10.1038/s44220-023-00066-4

17. Granda D, Szmidt MK, Kaluza J. Is Premenstrual Syndrome Associated with Inflammation, Oxidative Stress and Antioxidant Status? A Systematic Review of Case–Control and Cross-Sectional Studies. Antioxidants. 2021;10(4):604. doi:10.3390/antiox10040604

18. Bertone-Johnson ER, Ronnenberg AG, Houghton SC, et al. Association of inflammation markers with menstrual symptom severity and premenstrual syndrome in young women. Human Reproduction. 2014;29(9):1987–1994. doi:10.1093/humrep/deu170

19. Hantsoo L, Epperson CN. Premenstrual Dysphoric Disorder: Epidemiology and Treatment. Curr Psychiatry Rep. 2015;17(11):87. doi:10.1007/s11920-015-0628-3

20. Nur MM, Romano ME, Siqueira LM. Premenstrual Dysphoric Disorder in an Adolescent Female. Journal of Pediatric and Adolescent Gynecology. 2007;20(3):201–204. doi:10.1016/j.jpag.2006.09.014

21. Lu D, Aleknaviciute J, Bjarnason R, Tamimi RM, Valdimarsdóttir UA, Bertone-Johnson ER. Pubertal development and risk of premenstrual disorders in young adulthood. Hum Reprod. 2021;36(2):455–464. doi:10.1093/humrep/deaa309

22. Peper JS, Dahl RE. Surging Hormones: Brain-Behavior Interactions During Puberty. Current directions in psychological science. 2013;22(2):134. doi:10.1177/0963721412473755

23. Lacroix AE, Gondal H, Shumway KR, Langaker MD. Physiology, Menarche. In: StatPearls. StatPearls Publishing; 2024. Accessed October 20, 2024. http://www.ncbi.nlm.nih.gov/books/NBK470216/

24. Hantsoo L, Riddle J. Treatment of Premenstrual Dysphoric Disorder (PMDD): Advances and Challenges. Advances in Psychiatry and Behavioral Health. 2021;1(1):91–106. doi:10.1016/j.ypsc.2021.05.009

25. Kendler KS, Silberg JL, Neale MC, Kessler RC, Heath AC, Eaves LJ. Genetic and environmental factors in the aetiology of menstrual, premenstrual and neurotic symptoms: a population-based twin study. Psychological Medicine. 1992;22(1):85–100. doi:10.1017/S0033291700032761

26. Akker OBA van den, Stein GS, Neale MC, Murray RM. Genetic and Environmental Variation in Menstrual Cycle: Histories of Two British Twin Samples. Acta geneticae medicae et gemellologiae: twin research. 1987;36(4):541–548. doi:10.1017/S0001566000006929

27. McEvoy K, Osborne LM, Nanavati J, Payne JL. Reproductive Affective Disorders: a Review of the Genetic Evidence for Premenstrual Dysphoric Disorder and Postpartum Depression. Curr Psychiatry Rep. 2017;19(12):94. doi:10.1007/s11920-017-0852-0

28. Pearlstein T, Steiner M. Premenstrual dysphoric disorder: burden of illness and treatment update. J Psychiatry Neurosci. 2008;33(4):291–301.

29. Reeves RR, Ladner ME. Antidepressant-Induced Suicidality: An Update. CNS Neurosci Ther. 2010;16(4):227–234. doi:10.1111/j.1755-5949.2010.00160.x

30. Pearlstein T. Treatment of Premenstrual Dysphoric Disorder: Therapeutic Challenges. Expert Rev Clin Pharmacol. 2016;9(4):493–496. doi:10.1586/17512433.2016.1142371

31. Hashmi A, Bangash F, Leontieva L. Navigating Unique Diagnostic and Therapeutic Challenges in Premenstrual Dysphoric Disorder: A Case Report. Cureus. 16(6):e63238. doi:10.7759/cureus.63238

32. Osborn E, Brooks J, O’Brien PMS, Wittkowski A. Suicidality in women with Premenstrual Dysphoric Disorder: a systematic literature review. Arch Womens Ment Health. 2021;24(2):173–184. doi:10.1007/s00737-020-01054-8

33. The ABCD study: understanding the development of risk for mental and physical health outcomes | Neuropsychopharmacology. Accessed October 21, 2024. https://www.nature.com/articles/s41386-020-0736-6

34. Naik SS, Nidhi Y, Kumar K, Grover S. Diagnostic validity of premenstrual dysphoric disorder: revisited. Front Glob Womens Health. 2023;4:1181583. doi:10.3389/fgwh.2023.1181583

35. Fan CC, Loughnan R, Wilson S, Hewitt JK. Genotype data and derived genetic instruments of Adolescent Brain Cognitive Development Study® for better understanding of human brain development. Behav Genet. 2023;53(3):159–168. doi:10.1007/s10519-023-10143-0

36. Resources - PLINK 2.0. Accessed March 2, 2026. https://www.cog-genomics.org/plink/2.0/resources#phase3_1kg

37. Syed M, Walter C, Meyer HV. plinkQC: An Integrated Tool for Ancestry Inference, Sample Selection, and Quality Control in Population Genetics. bioRxiv. Preprint posted online November 28, 2025:2025.11.25.690541. doi:10.1101/2025.11.25.690541

38. Abraham G, Inouye M. Fast Principal Component Analysis of Large-Scale Genome-Wide Data. PLOS ONE. 2014;9(4):e93766. doi:10.1371/journal.pone.0093766

39. Willer CJ, Li Y, Abecasis GR. METAL: fast and efficient meta-analysis of genomewide association scans. Bioinformatics. 2010;26(17):2190–2191. doi:10.1093/bioinformatics/btq340

40. Zhou W, Nielsen JB, Fritsche LG, et al. Efficiently controlling for case-control imbalance and sample relatedness in large-scale genetic association studies. Nat Genet. 2018;50(9):1335–1341. doi:10.1038/s41588-018-0184-y

41. Risteys · F5_DEPRESSION_PSYCHOTIC. Accessed April 20, 2026. https://r11.risteys.finngen.fi/endpoints/F5_DEPRESSION_PSYCHOTIC

42. Risteys · N14_PREMENSTSYNDROM. Accessed April 20, 2026. https://r11.risteys.finngen.fi/endpoints/N14_PREMENSTSYNDROM

43. Ge T, Chen CY, Ni Y, Feng YCA, Smoller JW. Polygenic prediction via Bayesian regression and continuous shrinkage priors. Nat Commun. 2019;10(1):1776. doi:10.1038/s41467-019-09718-5

44. Ruan Y, Lin YF, Feng YCA, et al. Improving Polygenic Prediction in Ancestrally Diverse Populations. Nature genetics. 2022;54(5):573. doi:10.1038/s41588-022-01054-7

45. Gamazon ER, Wheeler HE, Shah KP, et al. A gene-based association method for mapping traits using reference transcriptome data. Nat Genet. 2015;47(9):1091–1098. doi:10.1038/ng.3367

46. Barbeira AN, Dickinson SP, Bonazzola R, et al. Exploring the phenotypic consequences of tissue specific gene expression variation inferred from GWAS summary statistics. Nat Commun. 2018;9(1):1825. doi:10.1038/s41467-018-03621-1

47. Young H. Intrinsic contexts influence genetic regulation of gene expression in the frontal cortex.

48. Subramanian A, Narayan R, Corsello SM, et al. A Next Generation Connectivity Map: L1000 platform and the first 1,000,000 profiles. Cell. 2017;171(6):1437–1452.e17. doi:10.1016/j.cell.2017.10.049

49. Aslam S, Gupta V. Carbonic Anhydrase Inhibitors. In: StatPearls. StatPearls Publishing; 2026. Accessed May 18, 2026. http://www.ncbi.nlm.nih.gov/books/NBK557736/

50. Yan H, Ding Y, Guo W. Suicidality in patients with premenstrual dysphoric disorder–A systematic review and meta-analysis. Journal of Affective Disorders. 2021;295:339–346. doi:10.1016/j.jad.2021.08.082

51. Prasad D, Wollenhaupt-Aguiar B, Kidd KN, de Azevedo Cardoso T, Frey BN. Suicidal Risk in Women with Premenstrual Syndrome and Premenstrual Dysphoric Disorder: A Systematic Review and Meta-Analysis. J Womens Health (Larchmt). 2021;30(12):1693–1707. doi:10.1089/jwh.2021.0185

52. Highland HM, Wojcik GL, Graff M, et al. Predicted gene expression in ancestrally diverse populations leads to discovery of susceptibility loci for lifestyle and cardiometabolic traits. The American Journal of Human Genetics. 2022;109(4):669–679. doi:10.1016/j.ajhg.2022.02.013

53. Barbeira AN, Dickinson SP, Bonazzola R, et al. Exploring the phenotypic consequences of tissue specific gene expression variation inferred from GWAS summary statistics. Nat Commun. 2018;9(1):1825. doi:10.1038/s41467-018-03621-1

54. Murugesan K, Rebellow D, Kasagga A, Mon AM, Anwar S. Protein Tyrosine Phosphatases in Schizophrenia: A Review of Pathophysiology and Emerging Evidence. Cureus. 2026;18(1):e102418. doi:10.7759/cureus.102418

55. Haouari S, Vourc’h P, Jeanne M, et al. The Roles of NEDD4 Subfamily of HECT E3 Ubiquitin Ligases in Neurodevelopment and Neurodegeneration. International Journal of Molecular Sciences. 2022;23(7):3882. doi:10.3390/ijms23073882

56. Garzón Rodríguez N, Briceño-Balcázar I, Nicolini H, et al. Exploring the relationship between admixture and genetic susceptibility to attention deficit hyperactivity disorder in two Latin American cohorts. J Hum Genet. 2024;69(8):373–380. doi:10.1038/s10038-024-01246-5

57. Miller CJ, Golovina E, Gokuladhas S, Wicker JS, Jacobsen JC, O’Sullivan JM. Unraveling ADHD: genes, co-occurring traits, and developmental dynamics. Life Sci Alliance. 2025;8(5):e202403029. doi:10.26508/lsa.202403029

58. Demontis D, Walters GB, Athanasiadis G, et al. Genome-wide analyses of attention deficit hyperactivity disorder identify 27 risk loci, refine the genetic architecture, and implicate several cognitive domains. Nat Genet. 2023;55(2):198–208. doi:10.1038/s41588-022-01285-8

59. Cheng J, Liu A, Shi MY, Yan Z. Disrupted Glutamatergic Transmission in Prefrontal Cortex Contributes to Behavioral Abnormality in an Animal Model of ADHD. Neuropsychopharmacol. 2017;42(10):2096–2104. doi:10.1038/npp.2017.30

60. Garbett KA, Vereczkei A, Kálmán S, et al. Fibroblasts from patients with major depressive disorder show distinct transcriptional response to metabolic stressors. Transl Psychiatry. 2015;5(3):e523–e523. doi:10.1038/tp.2015.14

61. Wang X, Su M, Wang L, Zhou Y, Li N, Yang B. NEDD4 Like E3 Ubiquitin Protein Ligase Represses Astrocyte Activation and Aggravates Neuroinflammation in Mice with Depression via Paired Box 6 Ubiquitination. Neuroscience. 2023;530:144–157. doi:10.1016/j.neuroscience.2023.08.036

62. Iglesias MJ, Sanchez-Rivera L, Ibrahim-Kosta M, et al. Elevated plasma complement factor H related 5 protein is associated with venous thromboembolism. Nat Commun. 2023;14:3280. doi:10.1038/s41467-023-38383-y

63. Wang R, Yang D, Tu C, et al. Dynein axonemal heavy chain 10 deficiency causes primary ciliary dyskinesia in humans and mice. Front Med. 2023;17(5):957–971. doi:10.1007/s11684-023-0988-8

64. Yang Y, Bränn E, Zhou J, et al. Premenstrual disorders and risk of cardiovascular diseases. Nat Cardiovasc Res. 2025;4(8):1001–1010. doi:10.1038/s44161-025-00684-4

65. Carlini SV, Lanza di Scalea T, McNally ST, Lester J, Deligiannidis KM. Management of Premenstrual Dysphoric Disorder: A Scoping Review. Int J Womens Health. 2022;14:1783–1801. doi:10.2147/IJWH.S297062

66. Li RZ, Fan XX, Duan FG, et al. Proscillaridin A induces apoptosis and suppresses non-small-cell lung cancer tumor growth via calcium-induced DR4 upregulation. Cell Death Dis. 2018;9(6):696. doi:10.1038/s41419-018-0733-4

67. Wang Z, Liu J, Li M, et al. Integrated bioinformatics analysis uncovers characteristic genes and molecular subtyping system for endometriosis. Front Pharmacol. 2022;13:932526. doi:10.3389/fphar.2022.932526

68. Jiang Y hong, Shi Y, He Y ping, et al. Serine protease inhibitor 4-(2-aminoethyl)benzenesulfonyl fluoride hydrochloride (AEBSF) inhibits the rat embryo implantation in vivo and interferes with cell adhesion in vitro. Contraception. 2011;84(6):642–648. doi:10.1016/j.contraception.2011.03.017

69. Sani G, Kotzalidis GD, Panaccione I, et al. Low-Dose Acetazolamide in the Treatment of Premenstrual Dysphoric Disorder: A Case Series. Psychiatry Investig. 2014;11(1):95–101. doi:10.4306/pi.2014.11.1.95

70. Cheng M, Jiang Z, Yang J, et al. The role of the neuroinflammation and stressors in premenstrual syndrome/premenstrual dysphoric disorder: a review. Front Endocrinol. 2025;16. doi:10.3389/fendo.2025.1561848

71. Granda D, Szmidt MK, Kaluza J. Is Premenstrual Syndrome Associated with Inflammation, Oxidative Stress and Antioxidant Status? A Systematic Review of Case–Control and Cross-Sectional Studies. Antioxidants (Basel). 2021;10(4):604. doi:10.3390/antiox10040604

72. Wen X, Luca F, Pique-Regi R. Cross-Population Joint Analysis of eQTLs: Fine Mapping and Functional Annotation. PLOS Genetics. 2015;11(4):e1005176. doi:10.1371/journal.pgen.1005176

73. Gay NR, Gloudemans M, Antonio ML, et al. Impact of admixture and ancestry on eQTL analysis and GWAS colocalization in GTEx. Genome Biol. 2020;21(1):233. doi:10.1186/s13059-020-02113-0

74. Yaz: Uses, Side Effects, Dosage, and More. Healthline. August 31, 2023. Accessed October 20, 2024. https://www.healthline.com/health/drugs/yaz

