## supplement for "Identification of novel genomic risk loci in premenstrual dysphoric disorder via transcriptomic imputation in a multi-ancestral adolescent population"

| **questionnaire** | **question** | **description** | **possible values** | **wave** | **category** | **note** |
| --- | --- | --- | --- | --- | --- | --- |
| mh_p_ksads_ss | ksads_1_1_p | Symptom - Depressed Mood Present | 1 = has symptom | 3rd year follow up | mood swings and/or irritability and/or depressed mood and/or anxiety |  |
|  | ksads_1_3_p | Symptom - Irritability, Present |  |  |  |  |
|  | ksads_2_9_p | Symptom - Explosive Irritability, Present |  |  |  |  |
|  | ksads_15_91_p | Symptom - Often loses temper Present |  |  |  |  |
|  | ksads_1_157_p | Symptom - Hypersomnia Present |  |  | lethargy and/or overeating and/or hypersomnia and/or swelling and/or concentration issues and/or forgetfulness |  |
|  | ksads_1_159_p | Symptom - Fatigue, Present |  |  |  |  |
|  | ksads_14_400_p | Symptom - Forgetful in daily activities, Present |  |  |  |  |
|  | ksads_21_379_p | Symptom - Concentration problems, Present |  |  |  |  |
| mh_y_ksads_ss | ksads_1_1_t | Symptom - Depressed Mood, Present |  |  | mood swings and/or irritability and/or depressed mood and/or anxiety |  |
|  | ksads_1_3_t | Symptom - Irritability, Present |  |  |  |  |
|  | ksads_2_9_t | Symptom - Explosive Irritability, Present |  |  |  |  |
|  | ksads_15_91_t | Symptom - Often loses temper Present |  |  |  |  |
|  | ksads_1_157_t | Symptom - Hypersomnia, Present |  |  | lethargy and/or overeating and/or hypersomnia and/or swelling and/or concentration issues and/or forgetfulness |  |
|  | ksads_1_159_t | Symptom - Fatigue, Present |  |  |  |  |
|  | ksads_14_400_t | Symptom - Forgetful in daily activities, Present |  |  |  |  |
|  | ksads_21_379_t | Symptom - Concentration problems, Present |  |  |  |  |
| ph_y_pds | menstrualcycle5_y | Do you experience premenstrual symptoms, such as irritability, fatigue, etc., which start before a period and stop within a few days of bleeding? | 1-4 (4= severe, 1 = not at all) |  | premenstrual symptoms and degree of impairment | recoded to give 0 = not at all, 3 = severe |
|  | menstrualcycle6_y | Do your premenstrual symptoms interfere with your/her relationships with family and friends, productivity, and/or social life activities? |  |  |  |  |
| ph_y_pq | pain_last_month | Over the past month, have you had any aches or pains in your body? | 1 = yes |  | pain ( joint pain/ breast tenderness/ headaches) |  |

Table S1: Components to PMDD_score_. Follow up year 3 is used as this allows for a large sample of menstruating participants while also being the year with overall lowest missing data for relevant phenotype components and covariates.

| Analysis | N Participants | N SNPs | GWS | Nominal |
| --- | --- | --- | --- | --- |
| AFR | 384 | 6401647 | 0 | 43 |
| AMR | 415 | 6201816 | 0 | 56 |
| EUR | 1169 | 6025068 | 0 | 17 |
| SAS | 218 | 6072002 | 0 | 7 |

Table S2: Number of participants and SNPs tested per individual genetic ancestry group. GWS = n genome wide significant SNPs found, Nominal = number of nominally significant (p < 5x10^-6^) SNPs found.

[excel: nominal_snps.xls]

Table S3: Nominally significant (p < 5 x 10^-5^) SNPs from GWAS meta-analysis.

| **tissue** | **p** | **n_gene** |
| --- | --- | --- |
| Nerve_Tibial | 4.37E-06 | 11429 |
| Thyroid | 4.35E-06 | 11489 |
| Uterus | 5.56E-06 | 8991 |
| Esophagus_Muscularis | 4.66E-06 | 10719 |
| Whole_Blood | 5.44E-06 | 9185 |
| Artery_Tibial | 4.67E-06 | 10713 |
| Brain_Caudate_basal_ganglia | 5.05E-06 | 9898 |
| Brain_Cerebellar_Hemisphere | 5.14E-06 | 9726 |
| Skin_Sun_Exposed_Lower_leg | 4.45E-06 | 11248 |
| Testis | 3.90E-06 | 12831 |
| Esophagus_Mucosa | 4.68E-06 | 10675 |
| Brain_Cortex | 5.00E-06 | 9999 |
| Prostate | 4.98E-06 | 10034 |
| Breast_Mammary_Tissue | 4.78E-06 | 10466 |
| Brain_Nucleus_accumbens_basal_ganglia | 5.07E-06 | 9856 |
| Brain_Spinal_cord_cervical_c-1 | 5.62E-06 | 8904 |
| Colon_Sigmoid | 4.89E-06 | 10230 |
| Heart_Left_Ventricle | 5.25E-06 | 9525 |
| Liver | 5.71E-06 | 8759 |
| Adipose_Visceral_Omentum | 4.74E-06 | 10547 |
| Adipose_Subcutaneous | 4.63E-06 | 10809 |
| Spleen | 5.04E-06 | 9915 |
| Colon_Transverse | 4.83E-06 | 10355 |
| Adrenal_Gland | 5.25E-06 | 9519 |
| Minor_Salivary_Gland | 5.25E-06 | 9517 |
| Brain_Substantia_nigra | 5.85E-06 | 8549 |
| Brain_Hippocampus | 5.38E-06 | 9291 |
| Heart_Atrial_Appendage | 4.92E-06 | 10168 |
| Cells_EBV-transformed_lymphocytes | 5.90E-06 | 8471 |
| Artery_Coronary | 5.15E-06 | 9704 |
| Brain_Anterior_cingulate_cortex_BA24 | 5.38E-06 | 9302 |
| Ovary | 5.26E-06 | 9505 |
| Small_Intestine_Terminal_Ileum | 5.19E-06 | 9636 |
| Lung | 4.55E-06 | 10995 |
| Pancreas | 5.14E-06 | 9729 |
| Skin_Not_Sun_Exposed_Suprapubic | 4.58E-06 | 10928 |
| Brain_Frontal_Cortex_BA9 | 5.10E-06 | 9808 |
| Esophagus_Gastroesophageal_Junction | 4.88E-06 | 10240 |
| Brain_Amygdala | 5.77E-06 | 8665 |
| Brain_Hypothalamus | 5.29E-06 | 9451 |
| Cells_Cultured_fibroblasts | 4.76E-06 | 10501 |
| Brain_Cerebellum | 5.02E-06 | 9965 |
| Brain_Putamen_basal_ganglia | 5.26E-06 | 9510 |
| Vagina | 5.70E-06 | 8778 |
| Artery_Aorta | 4.74E-06 | 10542 |
| Muscle_Skeletal | 5.05E-06 | 9897 |
| PBMC | 6.25E-05 | 800 |
| Pituitary | 4.86E-06 | 10283 |
| Kidney_Cortex | 6.84E-06 | 7313 |
| Stomach | 5.05E-06 | 9892 |
| Mono | 0.00015823 | 316 |
| Tcell | 0.00016556 | 302 |
| Experiment | 1.02E-07 | 487880 |

Table S4: tissue-specific p value thresholds (Bonferroni adjusted) and number of genes tested per tissue. Experiment = experiment-wide p value threshold (Bonferroni adjusted).
